# Leisure-time physical activity, blood pressure trajectories, and hypertension risk across adulthood: observational and Mendelian randomization analyses in the CORDELIA-Catalunya Study

**DOI:** 10.64898/2026.12.10.26370113

**Authors:** Javier Hernando-Redondo, Sara Polo-Alonso, Anna Camps-Vilaró, Roberto Elosua, Marcelino Bermúdez-López, Pere Torán-Monserrat, Eleonora Fornara, José M. Valdivielso, Victor M López-Infante, Ainara Jiménez-Navarro, Eva Castro-Boqué, Raquel Cruz, Jaume Marrugat, Álvaro Hernáez

## Abstract

**Background:** Although leisure-time physical activity (LTPA) is associated with lower blood pressure (BP), its relationship with age-related lifelong systolic and diastolic BP (SBP, DBP) trajectories and the causal nature of these associations remain uncertain.

**Methods:** We pooled 15,504 adults (52% women; cohorts: REGICOR-ACRISC, ILERVAS, ARTPER) with baseline LTPA assessments, genotype data, and repeated BP measurements from electronic health records (1990-2024). LTPA was categorized above or below cohort-specific medians, and moderate-to-vigorous LTPA (MVLTPA) as <100 or ≥100 METs-min/day.

Mendelian randomization analyses compared participants above and below the median of a cardiorespiratory fitness polygenic risk score. BP trajectories were modeled using spline mixed-effects models. First occurrence of SBP ≥140 mmHg or DBP ≥90 mmHg was assessed using inverse probability-weighted Kaplan-Meier curves and Cox models.

**Results:** Higher LTPA was associated with slower SBP increases between ages 30-60 (+0.288 vs. +0.347 mmHg/year) and lower risk of reaching SBP ≥140 mmHg (HR 0.93, 95% CI 0.88-0.98). Adequate MVLTPA was also associated with lower risk (HR 0.90, 95% CI 0.83-0.96). Associations were stronger in women, while DBP findings were less consistent. Mendelian randomization analyses showed no consistent associations with lower BP increases or either BP threshold.

**Conclusions:** Higher LTPA was associated with modestly favorable lifelong SBP trajectories and lower risk of elevated BP across adulthood, particularly among women. However, genetic findings did not provide convergent evidence supporting a causal protective effect.

## INTRODUCTION

Hypertension is a major global public health challenge and one of the most important preventable causes of coronary heart disease, stroke, chronic kidney disease, and dementia. Hypertension is defined by persistently elevated blood pressure (BP), which may involve systolic blood pressure (SBP), diastolic blood pressure (DBP), or both^1^. Despite the availability of effective and affordable pharmacological treatment, global control rates remain unacceptably low, fewer than 20% of affected adults worldwide have adequately controlled BP^2^.

Alongside pharmacological treatment, lifestyle modifications are a cornerstone of the prevention and management of elevated BP ^3^. Physical activity is recommended in adults with or without hypertension to prevent and manage elevated blood pressure, with evidence supporting both aerobic and resistance exercise, particularly at moderate intensity^3–6^. Prospective studies have also associated lower physical activity levels with a higher risk of incident hypertension, particularly in young adulthood and midlife^7^. However, evidence linking leisure-time physical activity (LTPA) to lower BP is largely based on short-term exercise interventions and observational studies in tight age ranges rather than studies of age-related BP trajectories across the whole adulthood. This distinction is relevant because SBP and DBP change non-linearly with age, and their trajectories differ between women and men^8^. Whether habitual LTPA is associated with more favorable age-related SBP and DBP trajectories across adulthood, and whether these associations differ by sex, remains less well characterized. Electronic health records provide an opportunity to reconstruct such long-term trajectories using repeated BP measurements from routine clinical care and have previously been used to characterize epidemiological patterns of hypertension^9^.

Beyond characterizing long-term BP trajectories, establishing whether associations between LTPA and BP are causal remains challenging. Observational estimates are susceptible to residual confounding, reverse causation, and exposure misclassification, particularly when activity is self-reported^10^. Triangulating observational findings with complementary approaches relying on different assumptions may therefore strengthen causal inference^11^. Mendelian randomization (MR) provides one such approach, using genetic variants as instrumental variables to estimate the effects of modifiable exposures on outcomes with less susceptibility to confounding^12^. Concordant findings from multivariable and MR analyses can therefore strengthen causal interpretation^11^. However, applying MR directly to self-reported LTPA is not straightforward, because physical activity is a complex behavioral trait with limited genetic determination, raising concerns about weak instruments and key MR assumptions^13^. This limitation could be partly overcome by relying on physiological proxies of LTPA, such as cardiorespiratory fitness (CRF), which is closely linked to habitual LTPA and has a stronger genetic basis^14^. CRF reflects the integrated response of the cardiovascular and muscular systems to exercise^15^, is influenced by LTPA and genetic predisposition, and is therefore suitable for MR analyses under our hypothesis. We recently applied this triangulation framework in the CORDELIA-Catalunya Study, where self-reported LTPA and moderate-to-vigorous LTPA (MVLTPA) and genetically determined CRF provided convergent evidence supporting a potentially causal protective effect of physical activity on age-related BMI trajectories and obesity risk^16^, validating its application to other cardiometabolic risk factors. Thus, we investigated whether self-reported LTPA, MVLTPA, and genetically determined CRF are associated with age-related SBP and DBP trajectories across adulthood and incident hypertension in the CORDELIA-Catalunya Study, overall and separately in women and men. We triangulated conventional multivariable analyses of LTPA/MVLTPA with MR analyses of genetically determined CRF to assess whether both approaches provide convergent evidence for a potentially causal protective effect of physical activity on BP and hypertension risk.

## MATERIALS AND METHODS

### Study design and population

We conducted a prospective observational study using data from the three existing Catalan cohorts with self-reported LTPA information, genotype data, and repeated measures of BP included in the CORDELIA project: REGICOR-ACRISC, ILERVAS, and ARTPER^17^. Eligible participants were adults aged 30-90 years with baseline self-reported LTPA information, available genotype data, and at least two valid BP measurements recorded in electronic health records. The final number of participants included in the analysis was 15,504 who contributed with 162,700 repeated BP measurements. A total of 12,743 participants contributing 131,496 measurements were available for the MVLTPA analyses (**Figure 1**).

**Figure 1.**
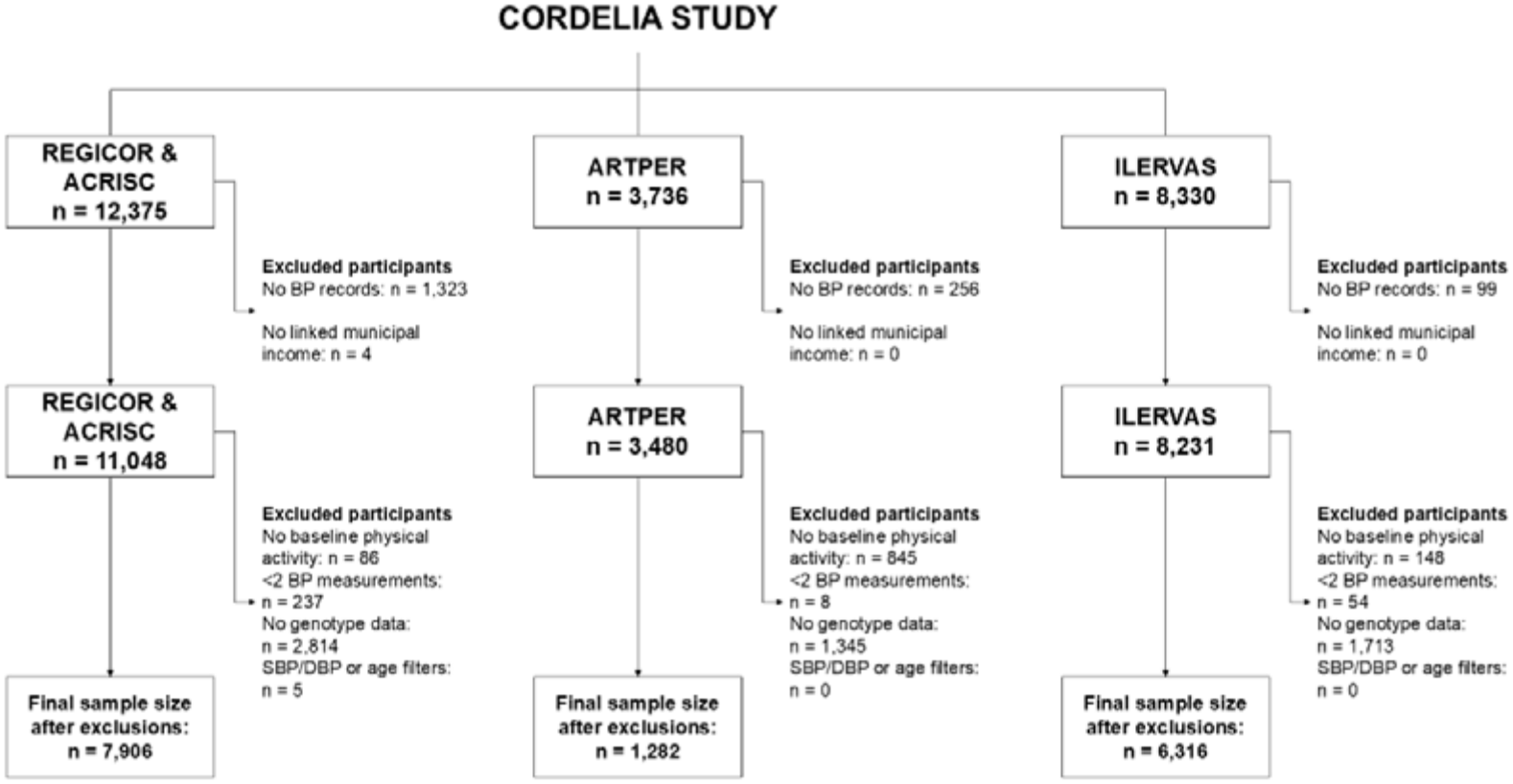
Flow chart of the selection of the analytical sample.

### Leisure-time physical activity

LTPA was assessed once, at the baseline visit of each participating cohort, and reflected the participant’s reported leisure-time physical activity during the preceding year. LTPA was estimated by the long version of the Minnesota questionnaire in REGICOR-ACRISC^18,19^, the short version of the Minnesota questionnaire in ARTPER^20^, and the long version of the IPAQ questionnaire in ILERVAS^21^. The questionnaires registered the frequency and duration of 67 (Minnesota, long version), 27 (IPAQ, long version), and 6 activities (Minnesota, short version) undertaken by the participants during the previous year. LTPA was expressed as metabolic equivalents of task-minute per day (MET-min/day), calculated by multiplying the METs linked to each activity by its average minutes per day and summing across all activities. METs-min/day due to moderate and vigorous activities were used to estimate MVLTPA levels in REGICOR-ACRISC and ILERVAS. MVLTPA was also used to estimate CRF in REGICOR-ACRISC using a prediction equation validated in Spanish adults that incorporates age, sex, resting heart rate, body mass index, and self-reported MVLTPA to estimate maximal oxygen consumption^15^, with the resulting estimates used to assess the assumptions underlying the MR analyses.

### Genetic predisposition for cardiorespiratory fitness

For the MR analyses, we used genetically determined CRF as a fitness-related phenotype that is biologically connected to MVLTPA. This choice was supported by evidence from exercise intervention studies demonstrating that aerobic exercise increases CRF, with greater improvements in maximal oxygen consumption occurring at moderate-to-vigorous exercise intensities and with higher exercise doses^22,23^. To construct the genetic instruments, we used summary statistics from the most recent genome-wide association study (GWAS) of objectively measured CRF that reported sex-stratified results^14^. The GWAS included 70,783 UK participants aged 40-69 years with available genotype data and CRF measurements obtained during a ramp exercise test. None of these participants were included in the CORDELIA Study^14^. Genetic variants associated with CRF were identified for the overall sample and separately for women and men. We computed participants’ polygenic risk scores (PRS) for CRF with PRS-CS, which jointly estimates posterior SNP effect sizes from GWAS summary statistics under a continuous shrinkage prior, accounting for linkage disequilibrium (LD) using an external reference panel ^24^. Each participant’s PRS was calculated as the sum of effect allele dosages weighted by the posterior mean effect sizes, with higher values indicating a higher genetically predicted CRF.

### Blood pressure and first occurrence of hypertension

Blood pressure measurement data was obtained from the Public Data Analysis for Health Research and Innovation Program of Catalonia (PADRIS) at the Agency for Health Quality and Assessment of Catalonia. PADRIS is focused on real-world data exploitation, and routinely links individual-level demographic, socioeconomic, and healthcare data (including primary care and hospital visits) generated from consultations within the Catalan healthcare system^25^. All data were anonymized, de-identified, and accessed in accordance with applicable regulations, ethical guidelines, and transparency principles. SBP and DBP (in mmHg) were extracted for each participant from the PADRIS registry. Repeated blood pressure measurements collected between 1990 and 2024 within the ranges 30-300 mmHg for SBP and 20-150 mmHg for DBP were included^26^. Each participant contributed repeated BP measurements only within the ages captured during their individual follow-up. By stitching together these partially overlapping age segments across all participants, we assembled a longitudinal dataset that collectively spans ages 30 to 90 years. The number of BP observations available for each age is reported in **Supplementary Table 1**. We defined separate SBP- and DBP-based events as the first recorded occurrence of SBP ≥140 mmHg or DBP ≥90 mmHg, respectively, among participants below the corresponding threshold at baseline. Participants with SBP ≥140 mmHg at their first available measurement were excluded from the SBP analysis, whereas those with DBP ≥90 mmHg were excluded separately from the DBP analysis.

### Other variables

The following information was harmonized for all the participants of the participating cohorts at the beginning of their follow-up: age (continuous), prevalence of diabetes (yes/no), prevalence of hypertension (yes/no), prevalence of hypercholesterolemia (yes/no), smoking status (never smoker, current smoker, and former smoker [no smoking in the last 12 months]), and a proxy for socioeconomic status (area-level income indicator: median of the municipality-specific annual mean net per-capita income for the participant’s municipality of residence, 2015-2023)^27^. The first 10 ancestry-informative genetic principal components (PCs) were also gathered to account for population stratification in MR analyses.

### Ethical aspects

This study was performed in line with the principles of the Declaration of Helsinki. The study protocol was approved by the Ethics Committee of the Parc de Salut Mar (reference 2024/11670/I; date: November 18, 2024). Approval for the CORDELIA Study was granted by the Ethics Committee of the Parc de Salut Mar (2023/10785/I, date: March 29, 2023). All cohorts obtained informed consent from their participants.

### Statistical analysis

We described normally distributed continuous variables with means ± standard deviations (SD), and categorical variables with proportions.

#### Multivariable regression

We modeled both SBP and DBP trajectories in the longitudinal, aggregated dataset spanning ages 30-90 years using smoothed cubic spline mixed-effects regression models, with participants as random effects^16,28,29^. In analyses with LTPA as the exposure, we modeled SBP and DBP trajectories across two groups defined by cohort-specific median of LTPA (below-median as reference versus above-median, accounting for between-cohort differences in the distribution and measure instruments of LTPA)^30^. In analyses with MVLTPA, we modeled compared participants with insufficient MVLTPA (<100 METs-min/d, reference) with adequate MVLTPA (≥100 METs-min/d) among REGICOR-ACRISC and ILERVAS participants. To allow different trajectories, models incorporated an interaction between age (the underlying time scale) and the LTPA/MVLTPA group. Analyses were adjusted for birth year, sex, and baseline prevalent diabetes, hypertension treatment, hypercholesterolemia, smoking status, and socioeconomic status. Before the analyses, we imputed missing data using a nonparametric random forest-based approach in the following covariates: diabetes (0.16%), hypercholesterolemia (0.28%), BMI (0.57%), hypertension (0.09%) and smoking status (0.56%). We graphed mean SBP and DBP trajectories and their 95% confidence intervals (CI) by group using model-based predictions. Thus, the values displayed in the trajectories represent predicted mean SBP and DBP derived from all available repeated measurements, rather than directly observed BP values. We estimated average between-group differences (with the lowest LTPA/MVLTPA group as the reference) at benchmark ages of 30, 40, 50, 60, 70, 80 and 90 using linear regressions. We also calculated the slopes of predicted values from 30 years to age 60 for SBP and age 50 for DBP, as the age-related peak in DBP occurs approximately 10 years earlier than that of SBP. As a sensitivity analysis, we assessed whether sex modified the associations by fitting models that added a sex × LTPA/MVLTPA group interaction and compared them with the base models using likelihood ratio tests, and repeated the trajectory analyses separately in women and men.

We also assessed the associations of LTPA and MVLTPA groups with the risk of first meeting the hypertension criteria, defined as SBP ≥140 mmHg and/or DBP ≥90 mmHg. Using the same LTPA levels and MVLTPA categories defined for the trajectory analyses, we plotted cumulative incidence from ages 30-90 years for LTPA/MVLTPA groups using Kaplan-Meier curves. To account for measured confounding in these curves, we applied inverse probability weighting based on a propensity score that included the same covariates as in the trajectory models, and we displayed weighted survival estimates with 95% confidence bands.

Additionally, we estimated hazard ratios for hypertension for LTPA/MVLTPA groups (relative to the lowest LTPA/MVLTPA group) using Cox proportional hazards models adjusted for the same covariates. As sensitivity analyses, we also investigated associations stratifying by sex.

#### Mendelian randomization analyses

We repeated the SBP and DBP trajectory and the analyses of the first occurrence of SBP ≥140 mmHg or DBP ≥90 mmHg using a one-sample MR framework^16^. We compared participants with the CRF-PRS below the median (reference) with those above the median (trajectories: smoothed cubic spline mixed-effects models; incidence of first occurrence of hypertension: weighted Kaplan-Meier curves and Cox proportional hazards models). Both analyses were adjusted only for the first 10 ancestry-informative genetic PCs.

We assessed the plausibility of the three key MR assumptions in our analyses: i. the genetic instrument is associated with the exposure (relevance); ii. there is no confounding of the instrument-outcome association by population stratification; and iii. the instrument affects the outcome only through the exposure (lack of horizontal pleiotropy)^13,16^. Regarding the relevance assumption, we quantified the strength of association between the CRF-PRS and the estimated CRF levels by reporting the F-statistic and the magnitude of the association^13,16^. We minimized confounding of the genetic instrument-outcome association due to population stratification by adjusting all MR analyses for the first 10 ancestry-informative PCs^16,31^. We assessed the lack of horizontal pleiotropy through several checks^11,32–35^. First, we evaluated the lack of association between CRF-PRS quartiles and the potential causes of horizontal pleiotropy, including baseline covariates in multivariable regression (sex, prevalent diabetes, prevalent hypercholesterolemia, smoking status, and socioeconomic status), as well as age, using linear regressions and controlling for multiple comparisons with the Bonferroni method. Second, to examine whether any association between the CRF-PRS and SBP and DBP operated independently of estimated CRF, we fitted a model for the cumulative average of SBP or DBP (mean of all available SBP or DBP measurements per participant, as the outcome) that included CRF-PRS quartiles (main exposure) and included the quartiles according to estimated CRF as an additional covariate. We quantified the attenuation of the CRF-PRS association after adjustment for estimated CRF, interpreting attenuation towards the null as evidence supporting an association operating through CRF rather than alternative pathways, consistent with a lack of horizontal pleiotropy. Finally, as a negative-control analysis, we verified the lack of association between the CRF-PRS quartiles and a variable theoretically unrelated to genetics (birth year), as an indication of no residual structure or broad pleiotropy.

All analyses were performed using R version 4.4.2. Code for data management and analysis is available at https://github.com/javifar/Lifelong-trajectories-of-PA.

## RESULTS

### Participants

The sample size of our study was 15,504 participants. The mean age at baseline was 53.2 years, and 52.4% were women. Baseline participant characteristics are presented in **Table 1**, with cohort-specific characteristics in **Supplementary Tables 1**, respectively.

**Table 1.** Population description.

| **Variable** | **All**<br>**(*n* = 15,504)** | **Men**<br>**(*n* = 7,377)** | **Women**<br>**(*n* = 8,127)** |
|---|---|---|---|
| Age, years (mean ± SD) | 53.2 ± 11.1 | 52.7 ± 11.4 | 53.7 ± 10.9 |
| Female sex (*n*, %) | 8,127 (52.4%) | - | - |
| Systolic blood pressure, mmHg (mean ± SD) | 130 ± 16.7 | 132 ± 15.9 | 128 ± 17.1 |
| Diastolic blood pressure, mmHg (mean ± SD) | 79.1 ± 10.4 | 80.4 ± 10.2 | 78.0 ± 10.4 |
| Prevalence of hypertension (*n*, %) | 5,444 (35.1%) | 2,626 (35.6%) | 2818 (34.7%) |
| Prevalence of diabetes (*n*, %) | 1,020 (6.58%) | 575 (7.79%) | 445 (5.48%) |
| Prevalence of hypercholesterolemia (*n*, %) | 6,456 (41.6%) | 3,108 (42.1%) | 3348 (41.2%) |
| Smoking status: |  |  |  |
| Current smoker (*n*, %) | 3,985 (25.7%) | 2,399 (32.5%) | 1,586 (19.5%) |
| Never smoked (*n*, %) | 7,361 (47.5%) | 2,100 (28.5%) | 5,261 (64.7%) |
| Former smoker (*n*, %) | 4,158 (26.8%) | 2,878 (39.0%) | 1,280 (15.7%) |
| Socioeconomic status, €/year (median, 1<sup>st</sup>-3<sup>rd</sup> quartile) | 13,162 (11,949-14,910) | 13,161 (11,949-14,755) | 13,180 (11,964-14910) |

### Lifelong blood pressure trajectories and risk of hypertension according to LTPA

Participants with above-median LTPA showed a slower increase in SBP between ages 30 and 60 than those with below-median LTPA (below-median: +0.347 mmHg/year, 95% CI 0.343 to 0.351; above-median: +0.288 mmHg/year, 95% CI 0.284 to 0.292; **Figure 2A** and **Supplementary Table 2**). Predicted SBP was lower in the above-median LTPA group from age 50 onwards (differences ranging from −0.58 to −0.30 mmHg; **Figure 2B**). Above-median LTPA was also associated with a lower hazard of first reaching an SBP of ≥140 mmHg (HR 0.93, 95% CI 0.88 to 0.98; overall cumulative incidence: 31.2%). The median age at first reaching this threshold was 55.5 years in the below-median group and 56.5 years in the above-median group (**Figure 2C**).

**Figure 2.**
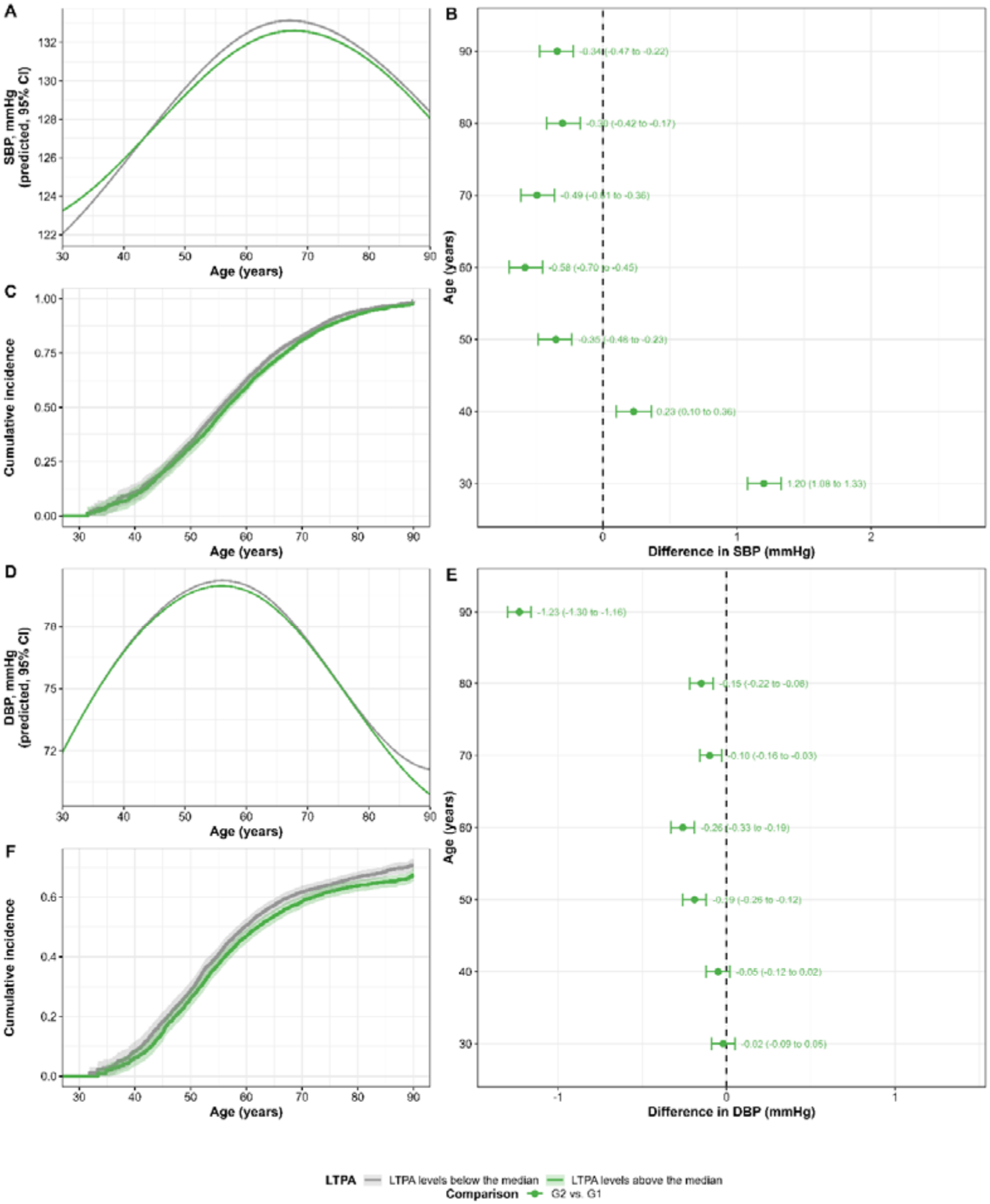
Systolic and diastolic blood pressure trajectories and cumulative incidence of elevated levels by LTPA level. LTPA was categorized as below (grey, reference) or above (green) the cohort-specific median. Elevated SBP and DBP were defined as values ≥140 mmHg and ≥90 mmHg, respectively. **A, D.** Predicted SBP and DBP trajectories between ages 30 and 90 years. **B, E.** Between-group differences in predicted SBP and DBP, with below-median LTPA as the reference group. **C, F.** Inverse probability-weighted Kaplan-Meier curves for the first occurrence of elevated SBP and DBP, respectively.

There were no substantial differences in the slopes of DBP increase between participants with below-median LTPA (+0.378 mmHg/year, 95% CI 0.375 to 0.382) and those with above-median LTPA (+0.387 mmHg/year, 95% CI 0.383 to 0.390) (**Figure 2D** and **Supplementary Table 2**). Between-group differences in predicted DBP between central ages (40-80) were also minimal, ranging from −0.26 to −0.05 mmHg (**Figure 2E**). However, above-median LTPA was associated with a lower hazard of first reaching a DBP of ≥90 mmHg (HR 0.94, 95% CI 0.88 to 0.998; overall cumulative incidence: 4.9%). The median age at first reaching this threshold was 59.7 years in the below-median group and 62.1 years in the above-median group (**Figure 2F**).

### Lifelong blood pressure trajectories and risk of hypertension according to MVLTPA

There were no substantial differences in the slopes of SBP increase between ages 40 and 60 among participants with insufficient MVLTPA (+0.322 mmHg/year, 95% CI 0.316 to 0.329) and those with adequate MVLTPA (+0.321 mmHg/year, 95% CI 0.312 to 0.329; **Figure 3A** and **Supplementary Table 2**). There were not consistent differences in predicted SBP values between MVLTPA groups (**Figure 3B**). However, adequate MVLTPA was associated with a lower hazard of first reaching an SBP of ≥140 mmHg (HR 0.90, 95% CI 0.83 to 0.96; overall cumulative incidence: 29.7%). The median age at first reaching this threshold was 55.8 years in the insufficient MVLTPA group and 56.3 years in the adequate MVLTPA group (**Figure 3C**).

**Figure 3.**
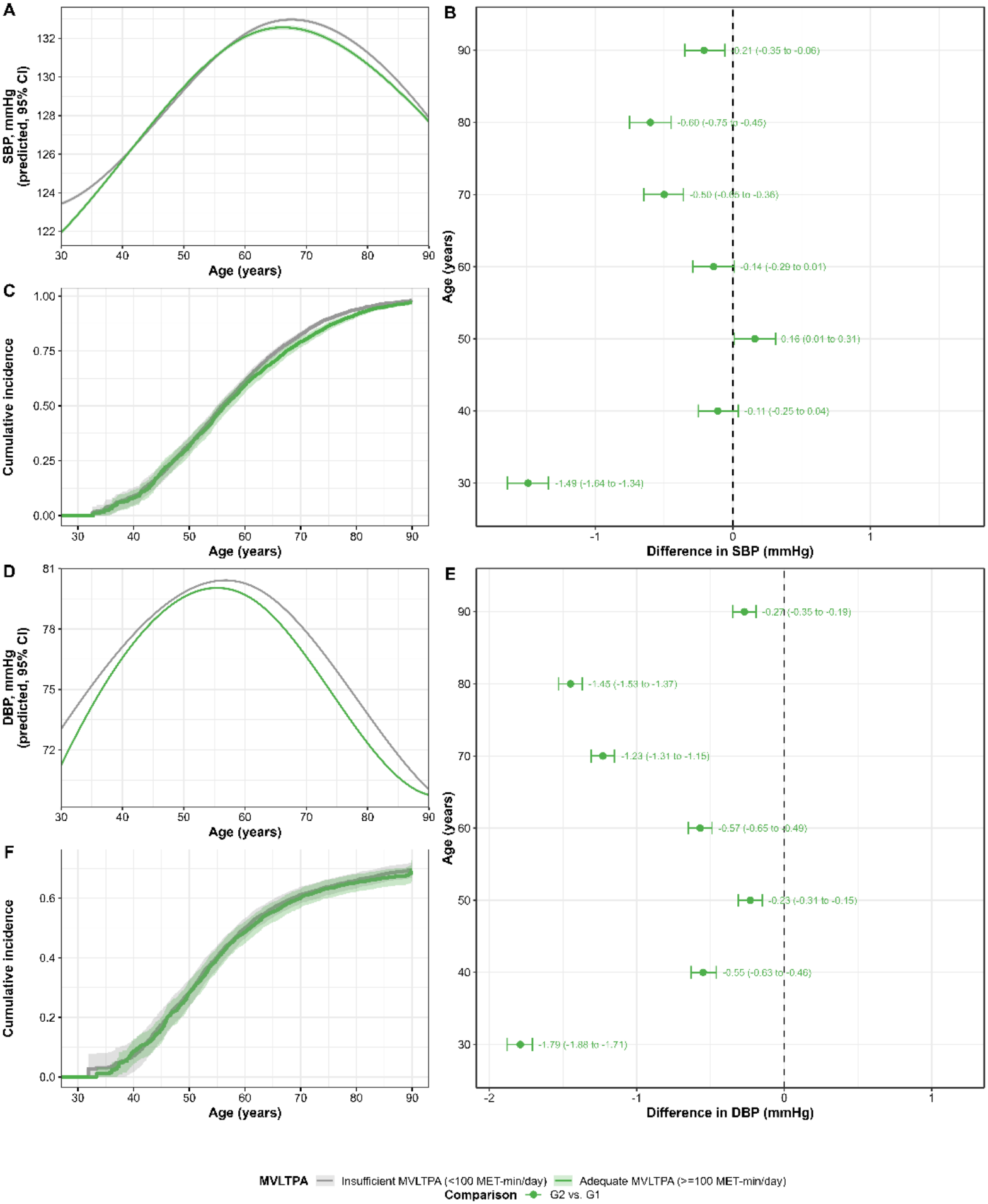
Systolic and diastolic blood pressure trajectories and cumulative incidence of elevated levels by MVLTPA level. MVLTPA was categorized as insufficient (0 to <100 MET-min/day; grey, reference) or adequate (≥100 MET-min/day; green). Elevated SBP and DBP were defined as values ≥140 mmHg and ≥90 mmHg, respectively. A, D. Predicted SBP and DBP trajectories between ages 30 and 90 years. B, E. Between-group differences in predicted SBP and DBP, with insufficient MVLTPA as the reference group. C, F. Inverse probability-weighted Kaplan–Meier curves for the first occurrence of elevated SBP and DBP, respectively.

DBP increased slightly faster between ages 40-50 among participants with adequate MVLTPA (+0.301 mmHg/year, 95% CI 0.292 to 0.310) than among those with insufficient MVLTPA (+0.269 mmHg/year, 95% CI 0.262 to 0.276; **Figure 3D** and **Supplementary Table 2**). Nevertheless, predicted DBP was lower in the adequate MVLTPA group between ages 40-80 (differences ranging from −1.45 to −0.23 mmHg, **Figure 3E**). This did not translate into clear differences in the hazard of first reaching a DBP of ≥90 mmHg (HR 0.96, 95% CI 0.88 to 1.05; overall cumulative incidence: 5.3%; **Figure 3F**).

### Lifelong blood pressure trajectories and risk of hypertension according to genetically determined cardiorespiratory fitness

SBP increased between ages 30 and 60 in both CRF-PRS groups, with a slightly slower increase among participants with below-median CRF-PRS (+0.391 mmHg/year, 95% CI 0.388 to 0.393) than among those below with above-median PRS values (+0.413 mmHg, 95% CI 0.412 to 0.413; **Figure 4A** and **Supplementary Table 2**). Between-group differences in predicted SBP between ages 40 and 80 were unclear, ranging from −0.28 to +0.15 mmHg (**Figure 4B**). No clear difference was observed in the hazard of first reaching an SBP of ≥140 mmHg (HR 1.04, 95% CI 0.99 to 1.09; **Figure 4C**).

**Figure 4.**
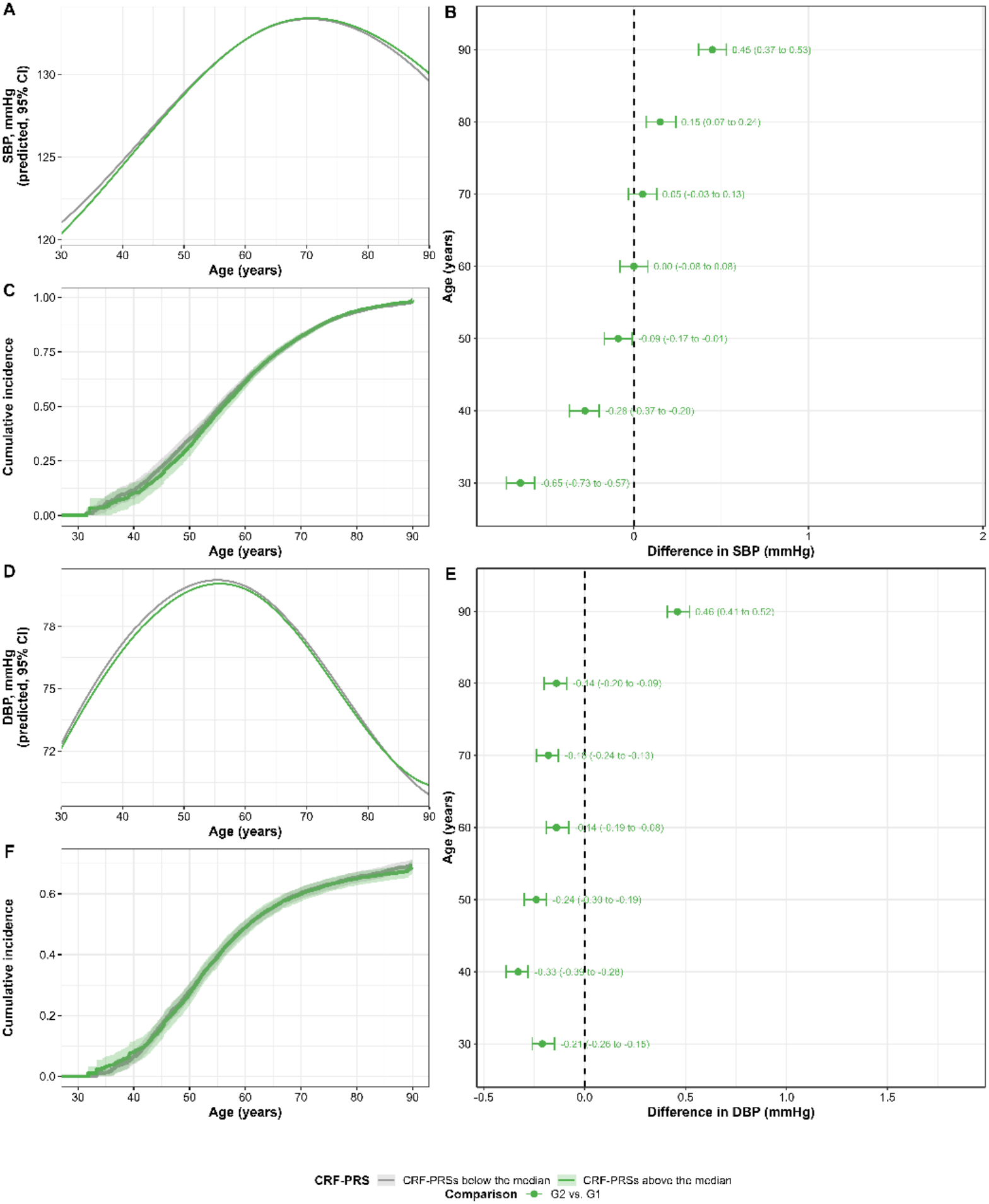
Systolic and diastolic blood pressure trajectories and cumulative incidence of elevated levels by CRF-PRS level. CRF-PRS was categorized as below (grey) or above (green) the median. Elevated SBP and DBP were defined as values ≥140 mmHg and ≥90 mmHg, respectively. A, D. Predicted SBP and DBP trajectories between ages 30 and 90 years. B, E. Between-group differences in predicted SBP and DBP, with below-median CRF-PRS as the reference group. C, F. Inverse probability-weighted Kaplan–Meier curves for the first occurrence of elevated SBP and DBP, respectively.

There were no substantial differences in the slopes of DBP increase between ages 30 and 50 among participants with below-median CRF-PRS (+0.398 mmHg/year, 95% CI 0.397 to 0.399) and those with above-median CRF-PRS (+0.393 mmHg/year, 95% CI 0.392 to 0.394; **Figure 4D** and **Supplementary Table 2**). Predicted DBP was generally lower in the above-median PRS group across ages 40 to 80 (differences ranging −0.33 to −0.14 mmHg; **Figure 4E**). There was no clear between-group difference in the hazard of first reaching a DBP of ≥90 mmHg (HR 0.98, 95% CI 0.92 to 1.04; **Figure 4F**).

### Assessment of Mendelian randomization assumptions

The MR assumption checks supported the validity of the analytical framework. The CRF-PRS was associated with estimated CRF, with an F-statistic of 8 and a positive association across PRS quartiles (β = 0.326, 95% CI 0.099 to 0.552; p-value = 0.005). All MR analyses were adjusted for the first 10 ancestry-informative genetic principal components to minimize potential confounding from population stratification. Regarding potential horizontal pleiotropy, no evidence of association was found for sex, age, year of birth, diabetes, hypercholesterolemia, socioeconomic status, or smoking (Bonferroni-adjusted p-values = 1.000, 1.000, 0.839, 1.000, 1.000, 0.077, and 0.210, respectively). Adjustment for estimated CRF attenuated the association between the standardized CRF-PRS and cumulative mean SBP by 60% (unadjusted β per 1-SD increase in CRF-PRS = −0.129 mmHg, 95% CI −0.378 to 0.12; adjusted β = −0.052 mmHg, 95% CI −0.295 to 0.191). However, no attenuation was observed for cumulative mean DBP (unadjusted β = −0.174 mmHg, 95% CI −0.329 to −0.019; adjusted β = −0.177 mmHg, 95% CI −0.332 to −0.022). Finally, the negative-control analysis showed no association between CRF-PRS quartiles and birth year (Bonferroni-adjusted p-value = 0.838).

### Sex-specific analyses

Observational associations were stronger in women, with higher LTPA and adequate MVLTPA associated with a lower risk of reaching SBP ≥140 mmHg in women (HR 0.90 and 0.86, respectively), but not in men. No clear associations were observed for DBP ≥90 mmHg in either sex. Analyses based on CRF-PRSs exposure showed no clear associations with either BP threshold in women or men. Further details are provided in **Supplementary Results, Supplementary Table 3** and **Supplementary Figures 1-6**.

## DISCUSSION

In this study of 15,504 adults, higher LTPA was associated with a slower increase in SBP up to age 60 and a lower risk of reaching SBP ≥140 mmHg. Adequate MVLTPA was also associated with a lower risk of this outcome. Associations with DBP trajectories and the risk of reaching DBP ≥90 mmHg were smaller and less consistent. However, genetic analyses did not reproduce the observational findings, showing no clear associations with the risk of reaching either BP threshold.

Our observational findings are consistent with previous studies linking higher physical activity to a lower risk of hypertension^36,37^. Similarly, the Lifelines cohort reported modestly lower SBP and DBP with higher leisure-time physical activity^38^. Randomized trials also support a BP-lowering effect of exercise training, although the magnitude varies according to baseline BP and exercise type^39^. These findings are compatible with our observational associations, particularly for SBP. Observational associations were stronger in women in our data, particularly for the risk of reaching SBP ≥140 mmHg. However, previous studies have reported inconsistent sex differences in the association between physical activity and BP, and evidence for effect modification by sex remains limited^5,40^. Nevertheless, differences in predicted BP levels were small, and the associations with DBP were less consistent, suggesting that the relationship between habitual LTPA and BP trajectories across adulthood may differ between SBP and DBP. This could be partly explained by the higher frequency of SBP-defined hypertension (5-6 times more frequent than DBP-defined hypertension according to our data) and the approximately 10-year later turning point in SBP trajectories compared with DBP, consistent with previous literature^41–43^. Additionally, exercise interventions generally produce smaller absolute reductions in DBP than in SBP^39,44^.

Despite these observational findings, the genetic analyses did not provide consistent evidence of an association. This lack of agreement provides limited support for a causal relationship between physical activity and lifelong BP trajectories or the development of elevated BP across adulthood. We previously applied this analytical framework in the CORDELIA-Catalunya Study and found convergent observational and genetic evidence suggesting a potentially causal association between physical activity and more favorable BMI trajectories and obesity risk^16^. This supports the utility of our analytical approach for identifying potentially causal associations between physical activity and cardiometabolic risk factors, although it does not guarantee consistent findings across different outcomes. The absence of similar agreement for BP suggests that the relationship between physical activity and BP may be weaker, that our approach may be affected by other biases, or that our approach is underpowered to assess potentially smaller effects. Previous genetic studies have also reported heterogeneous findings for genetically predicted physical activity-related traits and cardiovascular outcomes^45,46^. One possible explanation is that the causal effects of physical activity on BP are too small to be consistently detected in genetic analyses. Exercise interventions have demonstrated reductions in BP that are modest and strongly dependent on baseline BP. A meta-analysis of randomized trials reported SBP reductions of approximately 8 mmHg with endurance training among participants with hypertension, compared with approximately 2 mmHg among those with pre-hypertension and less than 1 mmHg among those with normal BP^44^. Subsequent systematic reviews have confirmed that BP reductions are generally greater among individuals with higher baseline BP^5,39^. Furthermore, these estimates come from structured exercise interventions, which may produce larger effects than habitual, unstructured LTPA^47^. The relatively small differences in SBP and DBP observed in our population-based cohort may therefore reflect modest underlying effects, which could be difficult to detect using genetic proxies with limited statistical power, as suggested by a previous MR study^48^. Another explanation is that LTPA and genetically predicted CRF may represent related but different exposures. CRF reflects habitual physical activity as well as genetic and physiological characteristics, while physical activity may also influence BP through mechanisms not fully captured by CRF, including changes in vascular function and autonomic regulation^14,15,49^. Furthermore, our previous phenome-wide MR study suggested a complex relationship between CRF and BP regulation, showing associations between genetically predicted CRF and lower DBP and arterial stiffness, but higher SBP and pulse pressure^50^. Finally, the relatively limited strength of our genetic instrument may have reduced statistical power to detect small effects, while residual confounding or reverse causation in the observational analyses and differences in BP responses across ages and baseline BP levels may have further contributed to the lack of agreement between approaches^5,51^.

Our work presents several limitations. First, BP trajectories were reconstructed from partially overlapping age segments and calendar periods rather than from continuous follow-up of the same individuals across a pre-specified age range. Participants contributed measurements only when attending healthcare visits, and the validity of the estimated trajectories therefore relies on the assumption that, conditional on included covariates, missingness was at random. Although spline mixed-effects models incorporated all available repeated measurements, with age used as the time scale and adjustment for birth year, informative visiting patterns or attrition may still have distorted the reconstructed population-level trajectories. Second, BP measurements in routine care were not obtained according to a predefined study schedule or standardized research protocol. Visit frequency may have been related to BP or overall health, and EHR data did not systematically capture measurement conditions, device type, or adherence to standardized procedures^52^. Antihypertensive treatment may also have influenced the observed BP trajectories, particularly at older ages, potentially masking underlying BP increases. In addition, the outcomes were defined as the first recorded SBP ≥140 mmHg or DBP ≥90 mmHg, without confirmation across multiple visits as recommended by current guidelines. This may have introduced measurement error or misclassification of transient BP elevations, and the recorded date of threshold crossing may not reflect the actual onset of hypertension that persists over time. Third, estimates at older ages may have been affected by survivor and selection bias, as individuals who remained alive and represented in healthcare records may have differed from those who died or were lost to follow-up. Late-life BP patterns may therefore disproportionately reflect individuals with better health or longer follow-up. Fourth, the genetic analyses have their own limitations. The CRF-PRS showed modest instrument strength, raising concerns about limited statistical power^13^. Moreover, genetically predicted CRF is not fully equivalent to habitual physical activity, and although we found no evidence of horizontal pleiotropy across several complementary tests, it cannot be completely excluded. Consequently, these analyses should be interpreted as associations with genetically proxied CRF rather than direct genetic estimates of the causal effects of LTPA on BP. Fifth, LTPA and MVLTPA were measured at cohort recruitment, whereas EHR-derived BP measurements could precede, coincide with, or follow that assessment. Recruitment activity was therefore treated as a proxy for habitual activity, assuming some behavioural tracking across adulthood^53,54^. However, tracking is incomplete, activity may change over time, and associations involving pre-recruitment BP measurements should not be interpreted as prospective exposure effects. Self-reported activity may also be misclassified; accelerometer-based MVPA has shown stronger associations with incident disease than self-reported measures^55^. Validated questionnaires to estimate LTPA and MVLTPA differed between cohorts. Residual confounding and reverse causation may therefore have influenced the observational associations. Finally, our analyses were conducted in a general population from Mediterranean cohorts, and the generalizability of these findings to populations with different demographic characteristics, cardiovascular risk profiles, or genetic ancestries remains uncertain.

## CONCLUSIONS

In conclusion, higher LTPA was associated with a slower increase in SBP during early and middle adulthood and a lower risk of reaching SBP ≥140 mmHg, whereas associations with DBP were less consistent and genetic analyses did not provide convergent evidence supporting a causal relationship. Our study integrates repeated BP measurements spanning three decades and complementary observational and genetic approaches to investigate potential causal associations across adulthood. These findings support the association of habitual physical activity on favorable BP profiles, particularly SBP, while highlighting the uncertainty surrounding its causal contribution to lifelong BP trajectories. Future studies should validate these findings in larger and more diverse populations, incorporate repeated objective measurements of physical activity and BP, and use stronger genetic instruments to clarify the causal relationship between physical activity and lifelong BP regulation.

## ACKNOWLEDGMENTS

The CORDELIA team thanks: (1) all participants from the individual cohorts; (2) the health personnel and fieldwork coordinators who enabled collection of data and biological samples; (3) Marta Cabañero for building the study database; (4) Esmeralda Gómez for project management; (5) the Hospital del Mar Research Institute laboratory team (Daniel Muñoz-Aguayo, Gemma Blanchart, and Sònia Gaixas) for DNA extraction and quality control; and (6) the teams at the Centro Nacional de Genotipado and the Centro Singular de Investigación en Medicina Molecular y Enfermedades Crónicas for genotyping and support with genotyped data quality control. CIBER de Enfermedades Cardiovasculares (CIBERCV) and CIBER de Enfermedades Raras (CIBERER) are initiatives of Instituto de Salud Carlos III (Madrid, Spain) and are financed by the European Regional Development Fund.

## FUNDING

This work was supported by the European Commission (Marie Curie-Sklodowska Actions HORIZON-MSCA-2024-PF-01, grant number 101201060), the Government of Catalonia (grant number 2021 SGR 00144 and 2025 SGR 00110), Instituto de Salud Carlos III (PMP22/00033, PI24/00182, CB16/11/00229, and FI25/00006) and co-funded by the European Union. The CORDELIA Study variable harmonization and genotyping were funded by Instituto de Salud Carlos III and co-funded by the European Union (PMP22/00033, PI21/00040, and PI21/00163). The funders had no role in the study design; the collection, analysis, and interpretation of data; in the writing of the report; or in the decision to submit the article for publication.

## CONFLICT OF INTEREST

The authors declare no conflicts of interest.

## AUTHOR CONTRIBUTIONS

Conceptualization and Methodology: Á.H. Project administration: J.M. and Á.H. Formal analysis: J.H.-R. Visualization: J.H.-R. Supervision: Á.H. Writing-Original draft preparation: J.H.-R. Writing-Review and editing: S.P.-A., A.C.-V., R.E., E.F., M.B.L., P.T.-M., A.J.-N., J.M.V., V.M.L.-L., T.S.-F., S.C., R.C., J.M., and Á.H. J.H.-R. and Á.H. had full access to all the data in the study and take responsibility for its integrity and the data analysis. All authors read and approved the final manuscript.

## ETHICS

This study was performed in line with the principles of the Declaration of Helsinki. Approval for the study was granted by the Ethics Committee of the Parc de Salut Mar (2024/11670/I, date: November 18, 2024). Approval for the CORDELIA Study was granted by the Ethics Committee of the Parc de Salut Mar (2023/10785/I, date: March 29, 2023). All cohorts obtained written informed consent by their participants and were approved by the corresponding ethics committees.

## DATA AVAILABILITY

Due to national data-protection legislation and ethical restrictions, and because participants did not provide explicit written consent for open data sharing, the underlying study dataset cannot be deposited in a public repository. However, access for the purposes of bona fide collaborative research may be granted to qualified investigators upon reasonable request and subject to appropriate approvals and data-sharing agreements. Requests should be addressed to the CORDELIA Principal Investigator. All code used for database construction, data management, and statistical analyses is publicly available at https://github.com/javifar/Lifelong-trajectories-of-PA.

## Notes

### Competing Interest Statement

The authors have declared no competing interest.

