## Supplementary material for "Leisure-time physical activity, blood pressure trajectories, and hypertension risk across adulthood: observational and Mendelian randomization analyses in the CORDELIA-Catalunya Study"

**SUPPLEMENTARY MATERIALS**

**SUPPLEMENTARY RESULTS**

**Sex-stratified analyses**

For LTPA, above-median levels were associated with smaller increases in both SBP and DBP between ages 30 and 60 among women, whereas no corresponding pattern was observed among men (**Supplementary Table 3**). Above-median LTPA was associated with a lower hazard of first reaching an SBP of ≥140 mmHg in women (HR 0.90, 95% CI 0.84 to 0.96), but not in men (HR 1.00, 95% CI 0.93 to 1.08). No clear differences were observed in the hazard of first reaching a DBP of ≥90 mmHg in women (HR 0.94, 95% CI 0.86 to 1.03) or men (HR 0.95, 95% CI 0.87 to 1.04; **Supplementary Figures 1 and 2**).

For MVLTPA, adequate levels were associated with faster increases in both SBP and DBP between ages 30 and 60 in women and men (**Supplementary Table 3**). Nevertheless, adequate MVLTPA was associated with a lower hazard of first reaching an SBP of ≥140 mmHg in women (HR 0.86, 95% CI 0.77 to 0.95), but not in men (HR 0.95, 95% CI 0.87 to 1.05). No clear differences were observed in the hazard of first reaching a DBP of ≥90 mmHg in either women (HR 0.97, 95% CI 0.86 to 1.11) or men (HR 0.96, 95% CI 0.86 to 1.08; **Supplementary Figures 3 and 4**).

For MR analyses based on CRF-PRS, above-median levels were associated with slightly faster increases in SBP and DBP among women but slightly slower increases among men (**Supplementary Table 3**). However, above-median CRF-PRS was not associated with the hazard of first reaching an SBP of ≥140 mmHg (HR 1.02, 95% CI 0.95 to 1.09) or men (HR 1.06, 95% CI 0.98 to 1.13), or a DBP of ≥90 mmHg in women (HR 0.96, 95% CI 0.87 to 1.05) or men (HR 1.00, 95% CI 0.92 to 1.09; **Supplementary Figures 5 and 6**).

**SUPPLEMENTARY TABLES**

**Supplementary Table 1.** Baseline characteristics by cohort

|  | **REGICOR + ACRISC** *n* = 7906 | **ARTPER** *n* = 1282 | **ILERVAS** *n* = 6316 |
| --- | --- | --- | --- |
| Age at baseline, years (mean ± SD) | 55.0 ± 13.0 | 61.7 ± 7.6 | 49.2 ± 6,7 |
| Baseline BMI, kg/m^2^ (mean ± SD) | 27.2 ± 4.5 | 29.1 ± 4.5 | 28.9 ± 4.9 |
| Baseline prevalence of diabetes (*n*, %) | 822 (10.4%) | 198 (15.4%) | 0 (0%) |
| Baseline prevalence of hypertension (*n*, %) | 2,305 (29.2%) | 575 (44.9%) | 2,564 (40.6%) |
| Baseline prevalence of hypercholesterolemia (*n*, %) | 2,383 (30.1%) | 623 (48.6%) | 3,450 (54.6%) |
| Smoking status: |  |  |  |
| Current smoker (*n*, %) | 1,896 (24.0%) | 213 (16.6%) | 1,876 (29.7%) |
| Never smoked (*n*, %) | 4,173 (52.8%) | 699 (54.5%) | 2,489 (39.4%) |
| Former smoker (*n*, %) | 1,837 (23.2%) | 370 (28.9%) | 1,951 (30.9%) |
| Socioeconomic status, €/year (median, 1^st^-3^rd^ quartile) | 14,604  (13,364 to 14,910) | 11,933  (10,748 to 14,172) | 12,108  (11,688 to 12,916) |

**Supplementary Table 2.** Average annual changes in systolic and diastolic blood pressure according to physical activity and CRF-PRS groups

| **Exposure** | **Group** | **SBP, 30–60 years** | **SBP, 70–90 years** | **DBP, 30–50 years** | **DBP, 70–90 years** |
| --- | --- | --- | --- | --- | --- |
| **LTPA** | G1: Below median | 0.347  (0.343 to 0.351) | −0.233  (−0.239 to −0.226) | 0.387  (0.383 to 0.390) | −0.310  (−0.313 to −0.306) |
| **LTPA** | G2: Above median | 0.288  (0.284 to 0.292) | −0.225  (−0.232 to −0.219) | 0.378  (0.375 to 0.382) | −0.366  (−0.370 to −0.363) |
| **Exposure** | **Group** | **SBP, 40–60 years** | **SBP, 70–90 years** | **DBP, 40–50 years** | **DBP, 70–90 years** |
| **MVLTPA** | G1: Insufficient (0 to <100 MET-min/day) | 0.322  (0.316 to 0.329) | −0.250  (−0.257 to −0.244) | 0.269  (0.262 to 0.276) | −0.391  (−0.394 to −0.387) |
| **MVLTPA** | G2: Adequate (≥100 MET-min/day) | 0.321  (0.312 to 0.329) | −0.235  (−0.244 to −0.227) | 0.301  (0.292 to 0.310) | −0.343  (−0.347 to −0.339) |
| **Exposure** | **Group** | **SBP, 30–60 years** | **SBP, 70–90 years** | **DBP, 30–50 years** | **DBP, 70–90 years** |
| **CRF-PRS** | G1: Below median | 0.395  (0.394 to 0.395) | −0.188  (−0.192 to −0.183) | 0.398  (0.397 to 0.399) | −0.367  (−0.370 to −0.364) |
| **CRF-PRS** | G2: Above median | 0.413  (0.412 to 0.413) | −0.167  (−0.171 to −0.164) | 0.393  (0.392 to 0.394) | −0.335  (−0.338 to −0.332) |

**Supplementary Table 3.** Average annual changes in systolic and diastolic blood pressure according to physical activity and CRF-PRS groups stratified by sex

| **Exposure** | **Sex** | **Group** | **SBP, 30–60 years** | **SBP, 70–90 years** | **DBP, 30–50 years** | **DBP, 70–90 years** |
| --- | --- | --- | --- | --- | --- | --- |
| **LTPA** | Men | G1: Below  median | 0.183 (0.178 to 0.188) | −0.333 (−0.340 to −0.326) | 0.308 (0.304 to 0.312) | −0.393 (−0.397 to −0.388) |
| **LTPA** | Men | G2: Above median | 0.191 (0.187 to 0.196) | −0.327 (−0.335 to −0.320) | 0.369 (0.365 to 0.373) | −0.405 (−0.409 to −0.401) |
| **LTPA** | Women | G1: Below  median | 0.458 (0.452 to 0.463) | −0.197 (−0.206 to −0.188) | 0.424 (0.419 to 0.428) | −0.279 (−0.284 to −0.275) |
| **LTPA** | Women | G2: Above median | 0.415 (0.409 to 0.421) | −0.094 (−0.103 to −0.085) | 0.384 (0.380 to 0.388) | −0.312 (−0.317 to −0.308) |
| **Exposure** | **Sex** | **Group** | **SBP, 40–60 years** | **SBP, 70–90 years** | **DBP, 40–50 years** | **DBP, 70–90 years** |
| **MVLTPA** | Men | G1: Insufficient (0 to <100 MET-min/day) | 0.231 (0.223 to 0.239) | −0.475 (−0.483 to −0.467) | 0.261 (0.252 to 0.270) | −0.541 (−0.546 to −0.537) |
| **MVLTPA** | Men | G2: Adequate (≥100 MET-min/day) | 0.253 (0.245 to 0.262) | −0.330 (−0.339 to −0.322) | 0.313 (0.303 to 0.322) | −0.392 (−0.396 to −0.387) |
| **MVLTPA** | Women | G1: Insufficient (0 to <100 MET-min/day) | 0.419 (0.410 to 0.428) | −0.156 (−0.165 to −0.148) | 0.282 (0.273 to 0.291) | −0.328 (−0.332 to −0.323) |
| **MVLTPA** | Women | G2: Adequate (≥100 MET-min/day) | 0.390 (0.378 to 0.401) | −0.125 (−0.137 to −0.113) | 0.285 (0.274 to 0.296) | −0.291 (−0.297 to −0.286) |
| **Exposure** | **Sex** | **Group** | **SBP, 30–60 years** | **SBP, 70–90 years** | **DBP, 30–50 years** | **DBP, 70–90 years** |
| **CRF-PRS** | Men | G1: Below median | 0.282 (0.281 to 0.283) | −0.277 (−0.278 to −0.275) | 0.370 (0.369 to 0.372) | −0.424 (−0.425 to −0.422) |
| **CRF-PRS** | Men | G2: Above median | 0.253 (0.252 to 0.253) | −0.293 (−0.294 to −0.293) | 0.327 (0.326 to 0.328) | −0.412 (−0.414 to −0.411) |
| **CRF-PRS** | Women | G1: Below median | 0.515 (0.515 to 0.516) | −0.100 (−0.101 to −0.099) | 0.422 (0.421 to 0.423) | −0.311 (−0.313 to −0.310) |
| **CRF-PRS** | Women | G2: Above median | 0.574 (0.573 to 0.574) | −0.078 (−0.078 to −0.077) | 0.442 (0.441 to 0.443) | −0.277 (−0.279 to −0.276) |

**SUPPLEMENTARY FIGURES**

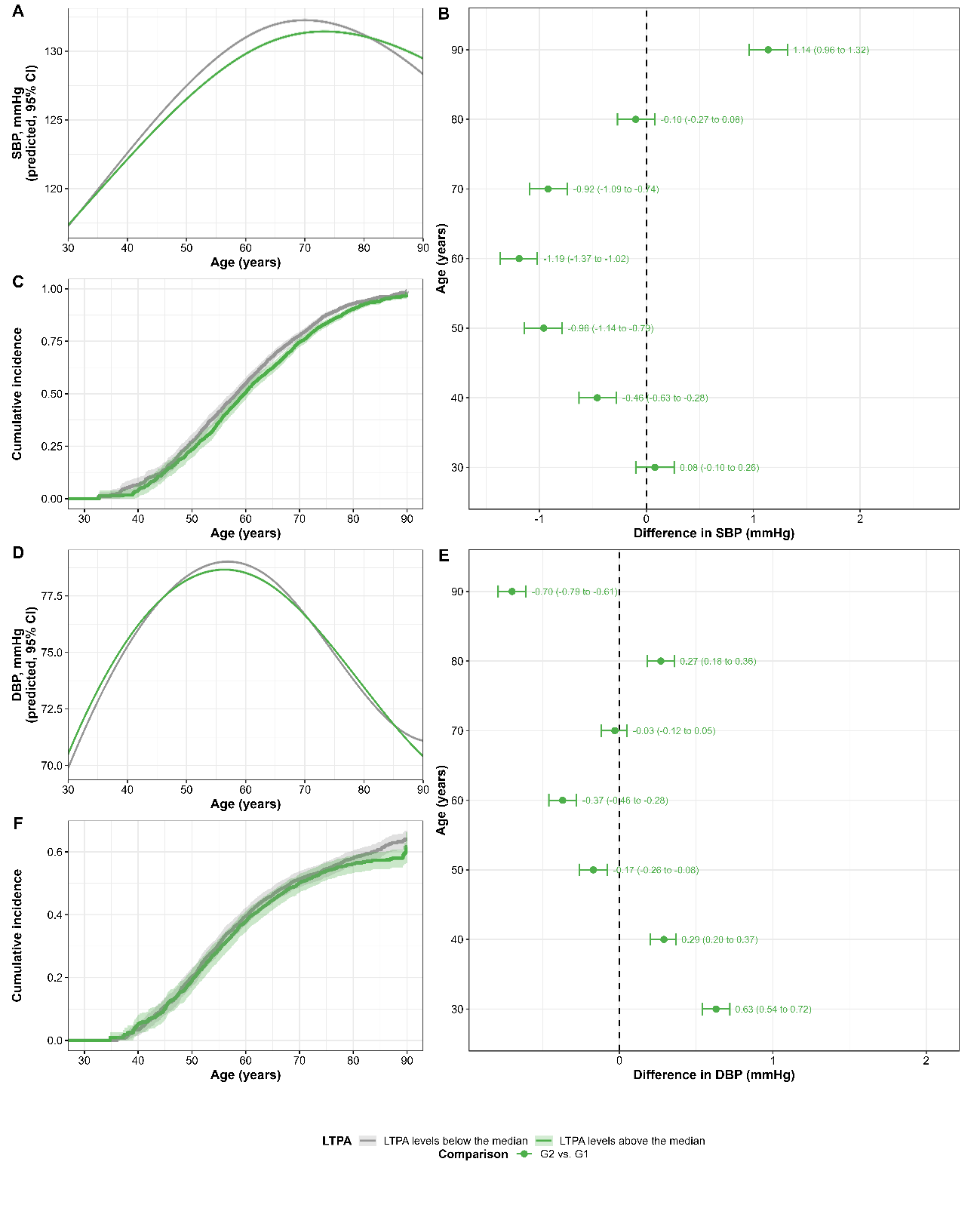
**Supplementary Figure 1.** **Systolic and diastolic blood pressure trajectories and cumulative incidence of elevated levels by LTPA level among women.** LTPA was categorized as below (grey) or above (green) the cohort-specific median. Elevated SBP and DBP were defined as values ≥140 mmHg and ≥90 mmHg, respectively. **A, D.** Predicted SBP and DBP trajectories between ages 30 and 90 years. **B, E.** Between-group differences in predicted SBP and DBP, with below-median LTPA as the reference group. **C, F.** Inverse probability-weighted Kaplan–Meier curves for the first occurrence of elevated SBP and DBP, respectively.

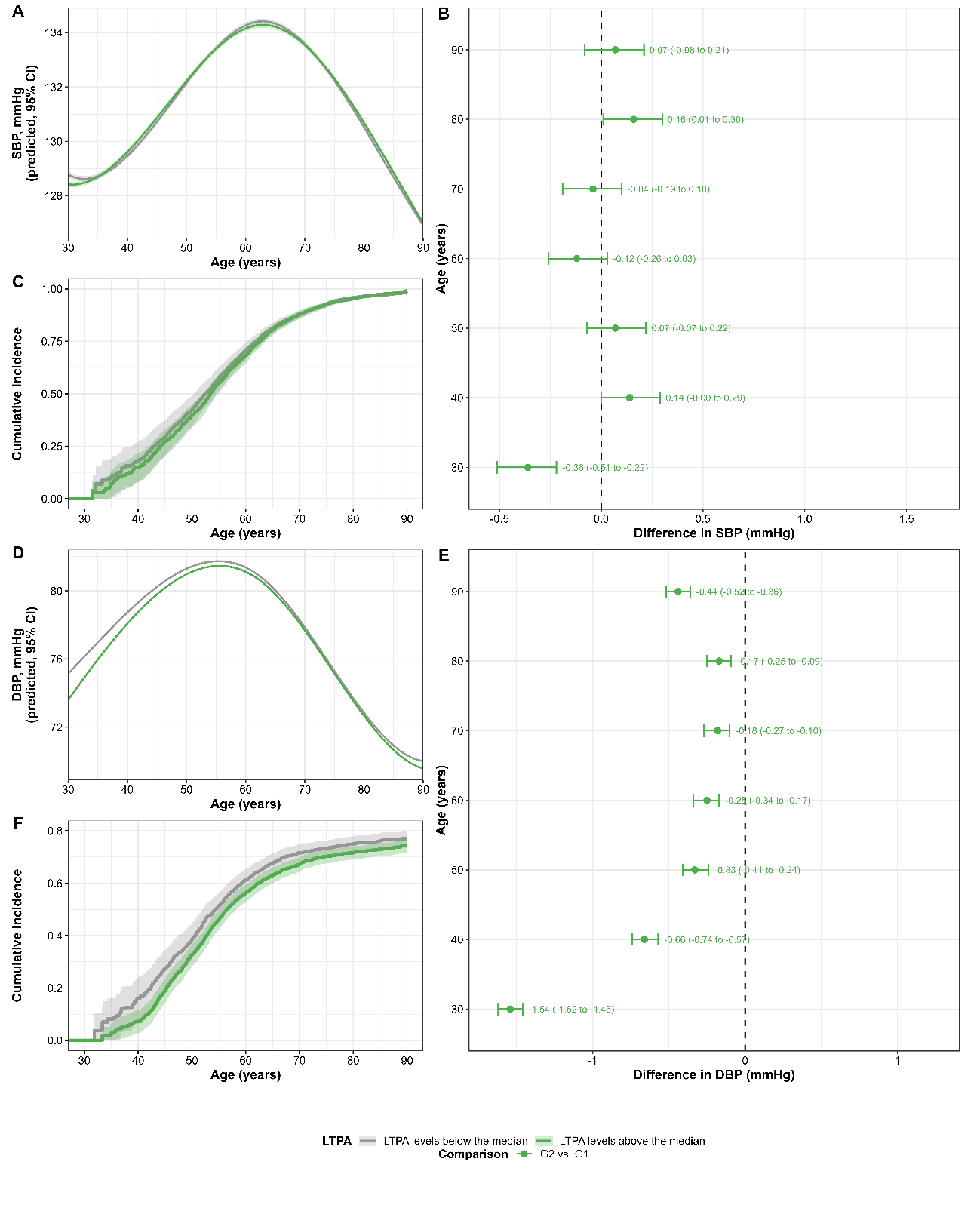
**Supplementary Figure 2. Systolic and diastolic blood pressure trajectories and cumulative incidence of elevated levels by LTPA level among men.** LTPA was categorized as below (grey) or above (green) the cohort-specific median. Elevated SBP and DBP were defined as values ≥140 mmHg and ≥90 mmHg, respectively. **A, D.** Predicted SBP and DBP trajectories between ages 30 and 90 years. **B, E.** Between-group differences in predicted SBP and DBP, with below-median LTPA as the reference group. **C, F.** Inverse probability-weighted Kaplan–Meier curves for the first occurrence of elevated SBP and DBP, respectively.

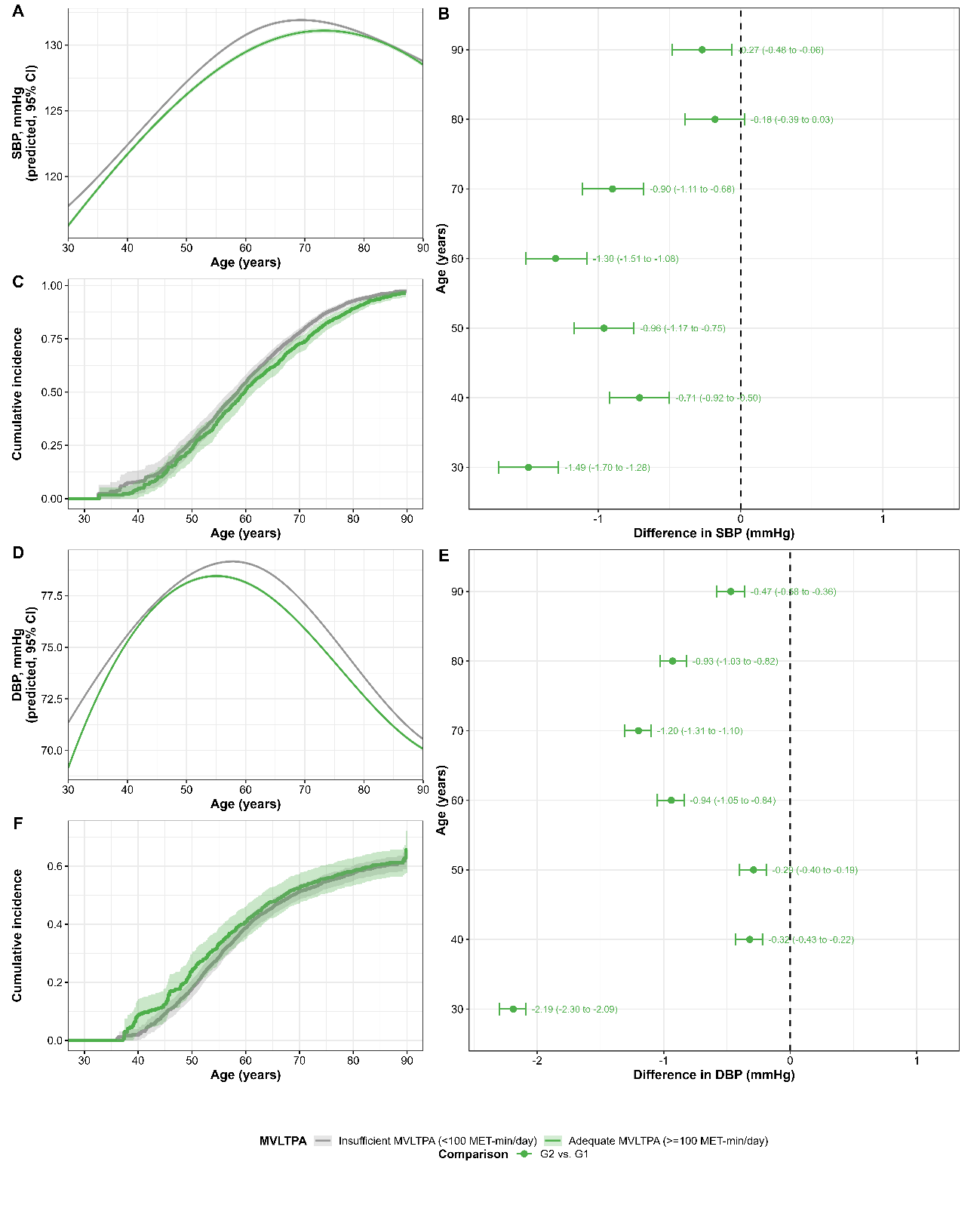
**Supplementary Figure 3. Systolic and diastolic blood pressure trajectories and cumulative incidence of elevated levels by MVLTPA level among women.** MVLTPA was categorized as insufficient (0 to <100 MET-min/day; grey) or adequate (≥100 MET-min/day; green). Elevated SBP and DBP were defined as values ≥140 mmHg and ≥90 mmHg, respectively. **A, D.** Predicted SBP and DBP trajectories between ages 30 and 90 years. **B, E.** Between-group differences in predicted SBP and DBP, with insufficient MVLTPA as the reference group. **C, F.** Inverse probability-weighted Kaplan–Meier curves for the first occurrence of elevated SBP and DBP, respectively.

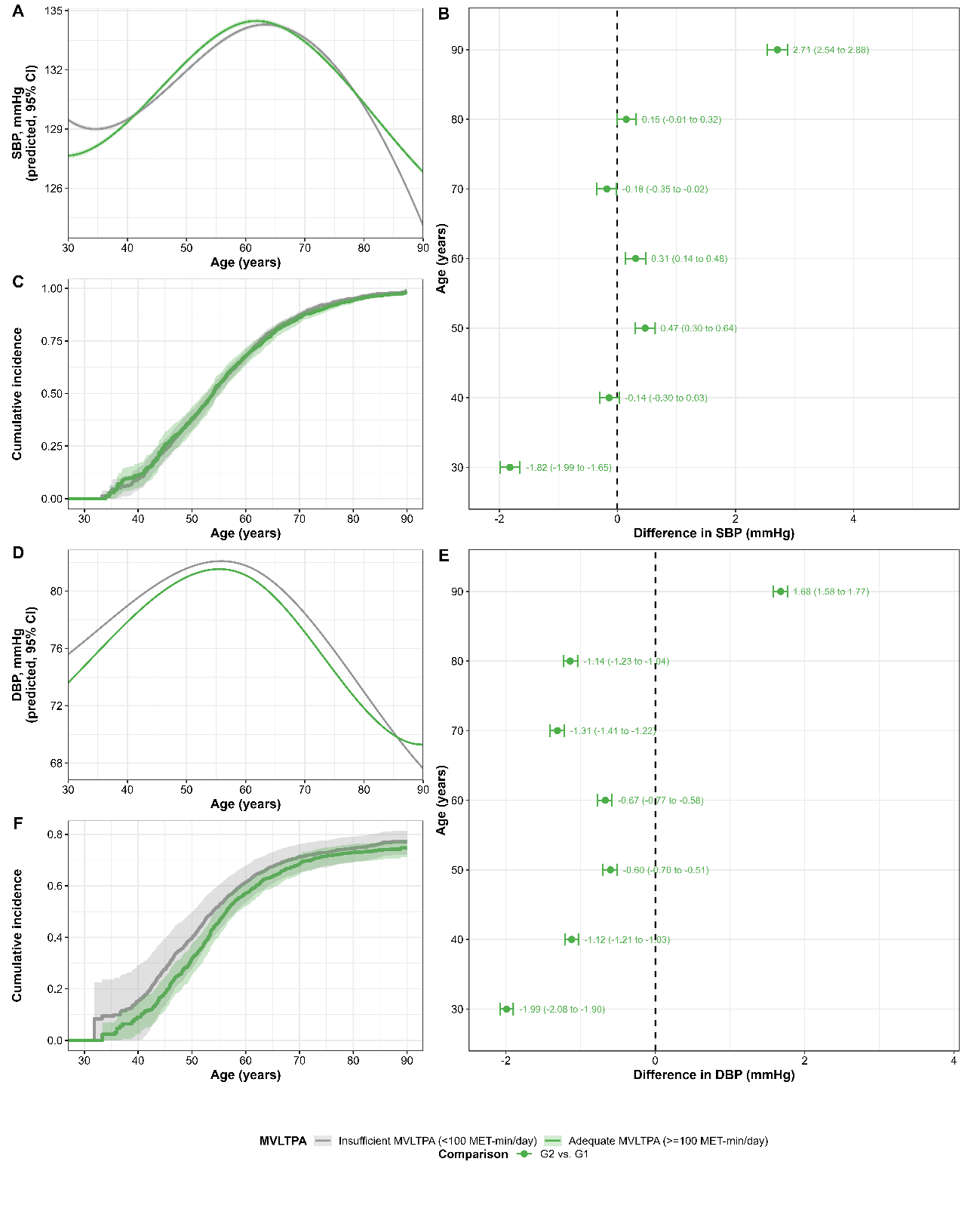
**Supplementary Figure 4. Systolic and diastolic blood pressure trajectories and cumulative incidence of elevated levels by MVLTPA level among men. MVLTPA was categorized as insufficient (0 to <100 MET-min/day; grey) or adequate (≥100 MET-min/day; green).** Elevated SBP and DBP were defined as values ≥140 mmHg and ≥90 mmHg, respectively. **A, D.** Predicted SBP and DBP trajectories between ages 30 and 90 years. **B, E.** Between-group differences in predicted SBP and DBP, with insufficient MVLTPA as the reference group. **C, F.** Inverse probability-weighted Kaplan–Meier curves for the first occurrence of elevated SBP and DBP, respectively.

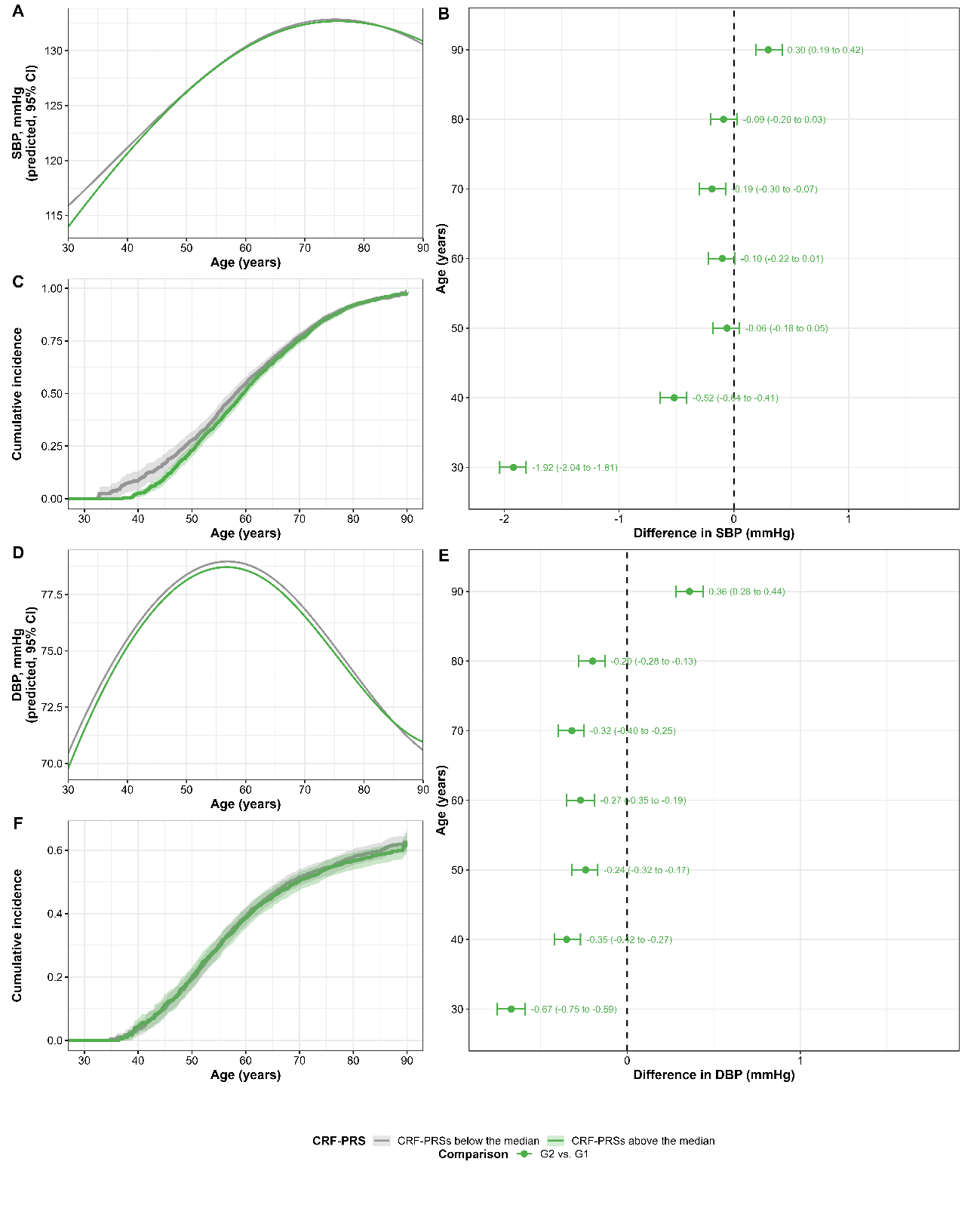
**Supplementary Figure 5. Systolic and diastolic blood pressure trajectories and cumulative incidence of elevated levels by CRF-PRS level among women.** CRF-PRS was categorized as below (grey) or above (green) the median. Elevated SBP and DBP were defined as values ≥140 mmHg and ≥90 mmHg, respectively. **A, D.** Predicted SBP and DBP trajectories between ages 30 and 90 years. **B, E.** Between-group differences in predicted SBP and DBP, with below-median CRF-PRS as the reference group. **C, F.** Inverse probability-weighted Kaplan–Meier curves for the first occurrence of elevated SBP and DBP, respectively.

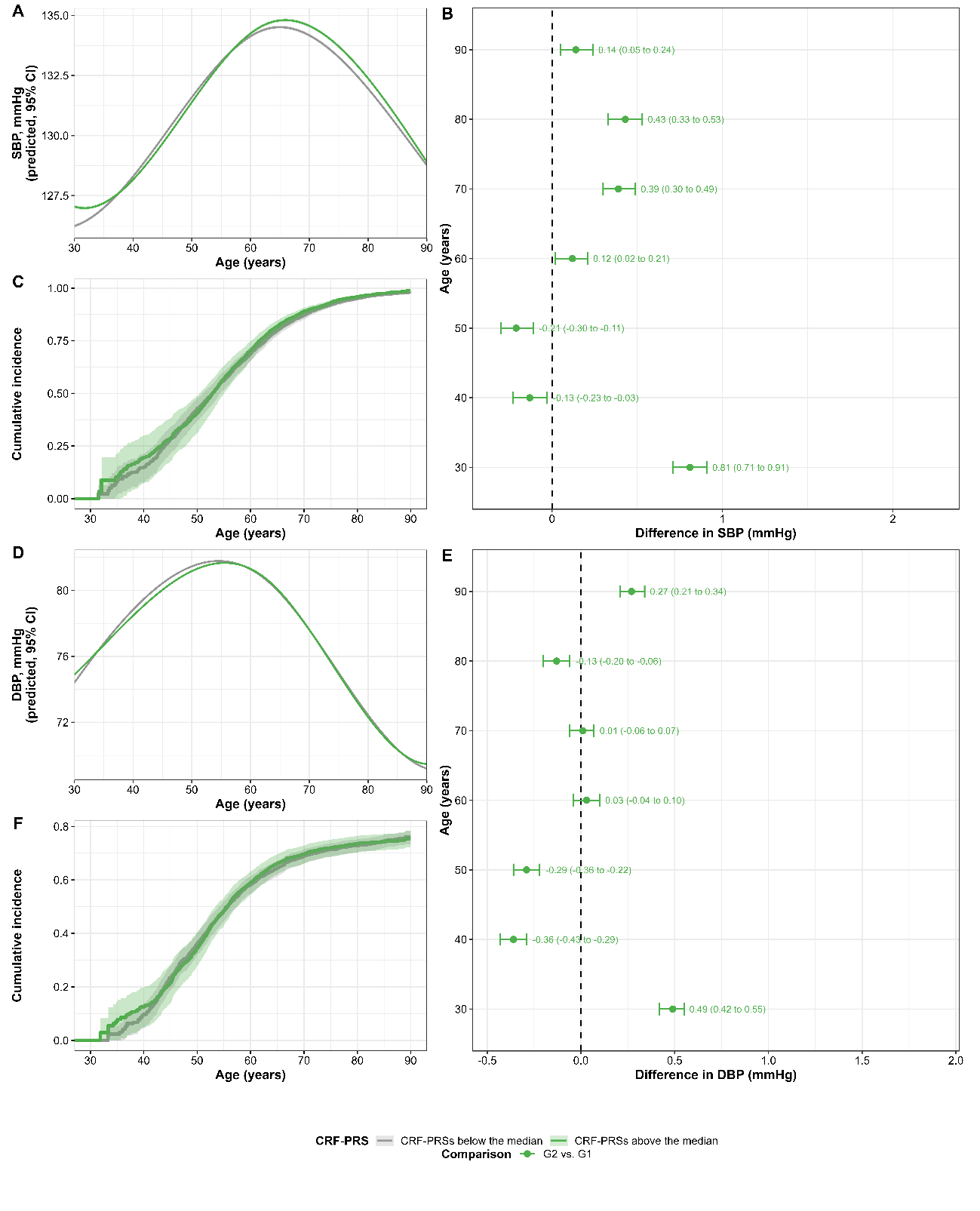
**Supplementary Figure 6. Systolic and diastolic blood pressure trajectories and cumulative incidence of elevated levels by CRF-PRS level among men.** CRF-PRS was categorized as below (grey) or above (green) the median. Elevated SBP and DBP were defined as values ≥140 mmHg and ≥90 mmHg, respectively. **A, D.** Predicted SBP and DBP trajectories between ages 30 and 90 years. **B, E.** Between-group differences in predicted SBP and DBP, with below-median CRF-PRS as the reference group. **C, F.** Inverse probability-weighted Kaplan–Meier curves for the first occurrence of elevated SBP and DBP, respectively.
